# Answer-Only SFT and GRPO on Paired Image Swaps in Medical VQA

**DOI:** 10.64898/2026.12.04.26369694

**Authors:** Anirudh Madarapu, Adithya Asokan, Abhinay Madarapu

## Abstract

Med-R1 reports that medical vision-language models fine-tuned with Group Relative Policy Optimization (GRPO) transfer to unseen imaging modalities better than with supervised fine-tuning (SFT), by multiple-choice accuracy, which can rise without using the image. We compare answer-only SFT and GRPO (not the published free-text reasoning recipe) on 1,536 *paired image swaps* from six OmniMedVQA modalities held out from post-training: the question and options stay fixed, the image is replaced by a same-source image, and the key follows that image’s dataset label. A deterministic image-blind predictor scores zero. We also find that 634 of 1,615 X-Ray test questions in Med-R1’s split use images byte-identical to training images. Qwen2.5-VL-3B is fine-tuned on X-Ray with each recipe on real and on uniform grey images, three seeds per arm. GRPO is 2.7 percentage points (pp) below SFT on ordinary held-out accuracy but +1.7 pp above it on the pairs (95% CI [+0.6, +2.8], conditional on the checkpoints and pairs; positive for all three seeds, two random redraws and one no-path-reuse construction). Both are below the untuned base (8.7% both correct; SFT 5.4%, GRPO 7.0%). ISIC 2020 contributed +1.65 of +1.68 pp; the reweighted estimate is −0.1 pp without ISIC 2020 and −0.1 pp without RadImageNet. SFT’s held-out gain over the base barely differs between real and grey test images (−0.03 pp, CI [−1.4, +1.5]; not equivalence). Ordinary accuracy gains should not be read as evidence that a recipe teaches image use.

## 1 Introduction

GRPO [18] with a verifiable reward, popularized by DeepSeek-R1 [7], has been used to post-train medical VLMs. Med-R1 [12] reports that GRPO-tuned Qwen2-VL transfers across eight imaging modalities of OmniMedVQA [11] better than SFT; this original-image comparison motivates our study, which does not explain it. MedGRPO [20] extends the recipe and Zhu et al. [28] study its fine-tuning choices for medical VQA, and Chu et al. [6] report, in their general-domain setting, that “SFT memorizes, RL generalizes”.

These claims rest on multiple-choice accuracy, and many medical VQA questions can be answered without the image [23,19,1,26]. A held-out accuracy gain may reflect better use of the image, better use of question and option priors, or better answer formatting. We probe these with three interventions: grey test images, grey training images, and paired questions whose key changes with the image.

### Contributions

1. **A leakage audit of Med-R1’s cross-modality split.** 634 of 1,615 X-Ray test questions use images byte-identical to images in the original X-Ray training split; 676 do when perceptual near-duplicates are included (Table 3).
2. **Paired image swaps.** Following the complementary-image idea of VQA v2 [9], each pair asks one verbatim question about two same-source images with different dataset labels, the key following each image’s label. We report their construction and provenance, a non-clinical applicability audit, clustering diagnostics, re-pairing and source sensitivity.
3. **A controlled comparison of two answer-only recipes.** SFT and GRPO share a prompt, output format, data and nominal update budget, with grey-image training controls and three seeds. The recipes still differ in rollout exposure, reward sparsity and learning rate, so we compare recipes as implemented, not objectives in isolation.

## 2 Related Work

### RL post-training for medical VLMs

Med-R1 [12] and MedGRPO [20] compare RL with SFT, or RL variants with each other, by accuracy on the original test images; we did not find an image-removed or image-replaced condition in their reported evaluations. Dr. GRPO [13] and DAPO [25] show that normalization and groups without reward variance shape GRPO training. Chu et al. [6] report that RL generalizes where SFT memorizes in their setting.

### Language priors, shortcuts and image reliance

VQA-CP [2] shifts answer priors; VQA v2 [9] pairs each question with a complementary image; HINT [17] and CSS [5] are training-side remedies; MMVP [22] and Winoground [21] test matched image–text discrimination. We claim no novelty for complementary-image testing. Medical imaging models are known to exploit non-diagnostic image cues such as hospital or acquisition markers [27,8], so dependence on the image is not the same as use of diagnostic evidence. Related medical probes include text-only audits [23,1], paired surgical questions [19], hard-negative image substitution [26] and hallucination benchmarks [24].

## 3 Data and Leakage Audit

We use the open-access OmniMedVQA subset [11] with Med-R1’s cross-modality splits [12]: 8 modalities, 71,333 training and 17,662 test questions.

### Deduplication

Images are identified by their path in the release. Each image is hashed exactly (MD5 of the file) and perceptually (imagehash.phash of the greyscale image: 64-bit DCT hash; near-duplicate if the Hamming distance is ≤ 4; spot check around the cutoff in Appendix D). In order: (1) hold out 400 X-Ray validation questions by image from the original X-Ray training split; (2) for each modality, drop test questions whose image near-duplicates any image of the original X-Ray training split (which contains the validation images), then sample 800 per modality; (3) drop training questions whose image near-duplicates a sampled test or validation image; (4) sample 4,000 training questions. Validation and test are therefore perceptually disjoint from each other and from training under this check; hash disjointness is not patient disjointness.

**– X-Ray test.** Against the full original X-Ray training split, 634 of 1,615 questions have an exact match and 676 an exact or near match. These are 609 and 649 unique test images; the split/donor matrix is in Table 3. We do not measure the effect on published accuracies.

**– Other.** One CT and one MR test question, and 60 training questions, are removed as near-duplicates.

**– Pairs.** In the original draw, no pair image is byte-identical to a study training or validation image (release-resolution MD5 matrix, Table 3). Two X-Ray anchors (pairs X-Ray-0 and X-Ray-3) are perceptual near-duplicates of study training images (Table 4); no held-out pair side is within pHash distance 4 of study training or validation, so the primary set is unchanged by removing them (+1.7 pp [+0.6, +2.8]). Eight X-Ray anchors are byte-identical to original X-Ray training images outside our training set; X-Ray pairs are descriptive only.

### Study splits

Training: 4,000 X-Ray questions from 12 sources. Validation: 400 X-Ray questions. Transfer test: 800 questions per modality, including OCT and in-modality X-Ray. The primary held-out set is the six modalities whose sources are not used in X-Ray training: CT, Dermoscopy, Fundus, MR, Microscopy and Ultrasound. OCT shares a source with X-Ray and is reported separately (Table 5). “Held-out” means held out from our post-training; the base model’s pretraining data cannot be checked.

## 4 Paired Image Swaps

### Construction

An image is its release-relative path. For each Med-R1 test question (at most one per path, in file order, excluding five source/question-type combinations with conflicting labels and X-Ray anchors in our training or validation sets), we draw a distractor option *b* with an eligible same-modality, same-source, same-question-type donor image labelled *b*, then one donor; *B* keeps the question and ordered options and its key is *b*. At most 400 pairs per modality are kept. The exact procedure, RNG streams and alternative draws are in Appendix B; counts are in Tables 7–12.

### Counts, reuse and clustering

There are 1,536 held-out pairs (CT 79, Dermoscopy 400, Fundus 166, MR 400, Microscopy 91, Ultrasound 400), plus 21 OCT and 122 X-Ray pairs, drawn from 20 modality/source/question-type combinations (15 distinct held-out source names; RadImageNet [14] spans CT, MR and Ultrasound). A donor can serve several anchors, and an image can appear in both roles. Connected components of the *A*–*B* image graph (1,098 on the held-out modalities; 28–92% of pairs per modality are singletons; at most 8 pairs per component) are the resampling clusters for all pair intervals.

### Applicability audit (non-clinical)

All 20 combinations were read as text (each asks for an image-level class). One random pair per combination (20 pairs; the planned “up to 20 per modality” was changed so every combination was seen) was checked by a non-clinician: the question applies to *B* (20/20), *B* is the same kind of image (20/20), and the 2 keys a non-expert can check (eye laterality, OLIVES) agree. The audit covers only these examples and caused no exclusions; diagnostic keys were not verified. We therefore interpret the endpoint as *consistency with swapped dataset labels*.

### Metrics and reference levels

*Both correct* (primary): the fraction of pairs answered correctly on both images. Also reported: accuracy on *A* and *B*, *any-switch* (the answer differs between the images) and *wrong-switch* (it differs but the pair is not fully correct). Under identical non-image inputs, a deterministic image-blind predictor scores exactly 0 on both correct; independent uniform guessing scores 1/*K*^2^ for *K* options, 9.8% on the macro average. A nonzero score shows dependence on some difference between the image inputs, not which feature is used.

## 5 Training Arms and Evaluation

### Model and training

All arms fine-tune Qwen2.5-VL-3B-Instruct [3] with LoRA [10] (*r*=64, α=128) on the seven attention and MLP projections (q, k, v, o, gate, up, down) of the language model; the vision tower is frozen and images are capped at 448^2^ pixels. One prompt builder and one model-input function serve SFT’s teacher-forced loss, GRPO’s rollouts and evaluation. The prompt ends with “Answer with the option letter only.”; the target is the letter, then the end-of-turn token (Appendix A).

**– SFT** minimizes cross-entropy on the two target tokens.

**– GRPO** samples *G*=8 completions per question (temperature 1, top-*p* 1, at most 4 new tokens; 64,000 per run). Sampled ids are cut after the first end-of-turn token, which is kept; without one, all returned continuation ids (up to four, including any padding or other stop token) are kept and the reward is 0. The reward is 1 if the completion ended and the text before the terminator is the correct letter, ignoring surrounding whitespace. The kept ids are decoded and *re-tokenized* for the loss. With *A_k_* = (*r_k_* − *r̅*)/(*s_r_* + 10^−4^) (*s_r_*: group sample standard deviation with Bessel’s correction), the loss is −*N*^−1^ ∑_k:Ak≠0_ *A_k_* ∑_t_ log *π_θ_*(*y_kt_*), summing over the re-tokenized completion (suffix mask) and *N* = ∑_k_ max(1, |*y_k_*|) over *all* completions, including zero-advantage groups. This is a GRPO-style implementation: each batch is one rollout followed by one update attempt, with no importance correction, no policy-ratio clipping and no KL term.

**– SFT-blank and GRPO-blank** use the same recipes with every training image replaced by a uniform grey 448×448 image (RGB 128).

All arms use the same 4,000 questions, 16 questions per update, 500 scheduled update attempts (2 epochs), AdamW (weight decay 0), a cosine schedule with 5% warm-up and gradient clipping at 1.0. This matches *nominal* exposure only.

### Learning rates and seeds

Candidates were {1, 2} × 10^−4^ for SFT and {1, 3}×10^−5^ for GRPO, three seeds each. Selection used seed-0, epoch-2 X-Ray validation accuracy, ties within 0.5 pp going to the lower rate: SFT and SFT-blank at 10^−4^, GRPO at 3×10^−5^, GRPO-blank at 10^−5^. Every arm and rate is reported in Table 17.

### Evaluation

Each checkpoint is evaluated on the transfer set with the real image, a grey image, a random swap (the image of another same-modality transfer row with a different path; no label or hash exclusion), and options only (question removed, grey image), and on the pairs. Transfer items were marked for an option shift independently with probability 0.25 (seed-0 stream; 1,222 held-out items, 25.5%); they are re-scored with option texts rotated by one position, and the chosen letter is mapped back to its text. Decoding is greedy (at most 8 new tokens; end-of-turn and end-of-text stop; the model’s default repetition penalty 1.05 was left on). *Constrained* scoring (primary) takes the argmax over the valid letters of the first-step processed scores; *strict* scoring requires the generation to be exactly one valid letter; *lenient* scoring applies a fixed parser (details and audit in Appendix A).

### Statistics

The primary contrast is GRPO minus SFT on both correct, averaged with equal weight over the six held-out modalities, at epoch 2, constrained scoring. For pair intervals, within each modality we draw as many components as observed, uniformly with replacement, and include all pairs of each drawn component with multiplicity; components are treated as exchangeable within modality, so a draw need not preserve source proportions. Within a contrast, one draw is shared by every checkpoint; modality means get equal weight; an arm’s score is the mean over its three seeds; the single base checkpoint is reused. The interval is the 2.5th–97.5th percentile of 2,000 draws; the RNG is reset to NumPy seed 0 for each contrast, so contrasts on the same cluster set share draws, while deletions and other draws change the clusters. Transfer intervals resample path clusters within modality (RNG details in Appendix A). Per-seed contrasts pair seeds by ID. Intervals condition on the checkpoints, source pools and realized pairs; they do not cover dependence across components (patients, slides, acquisitions), retraining or new pools. Secondary intervals are unadjusted.

### Chronology

The pre-training plan (commit a34da02) fixed epoch 2, constrained scoring, both correct as the primary endpoint, GRPO minus SFT as the primary contrast, and the learning-rate grid with selection by seed-0 X-Ray validation accuracy. After interim held-out results for 15 checkpoints had been inspected, the mid-project lock (commit ec12c4e) added the 0.5-pp tie rule, the real/grey interaction and component clustering, and renamed the switch endpoint. The primary contrast was chosen before inspection; its final interval procedure was not. The tie rule changes only the SFT-blank selection. Planned items that changed are listed in Table 2.

## 6 Results

### Transfer accuracy with real and grey test images

Relative to the untuned base (Tables 5 and 16), SFT gains +10.5 pp [+9.2, +11.9] with the real image and +10.5 pp [+9.1, +12.0] with a grey image. Both round to the same value; the paired gain difference (SFT*_real_* −base*_real_*)−(SFT*_grey_* −base*_grey_*) is −0.03 pp [−1.4, +1.5]. The mean estimated SFT gain difference was near zero; this is not equivalence and does not imply gains on the same items. SFT scores 69.9% with real images, 59.5% with grey images and 64.1% (descriptive) with a random swap. GRPO gains +7.9 pp [+6.7, +9.0] with the real image and +3.1 pp [+1.9, +4.3] with grey input (gain difference +4.8 pp [+3.4, +6.1]). GRPO-blank also has a positive gain difference (+4.1 pp [+2.7, +5.5]), so such a difference can arise without real training images. GRPO is *lower* than SFT in ordinary held-out accuracy (−2.7 pp [−3.5, −1.8]).

The base model’s strict accuracy (42.4%, 30.6% invalid outputs) is far below its constrained accuracy (59.4%). Of 57,600 held-out real-image generations of the 12 selected tuned checkpoints, 5 (all SFT-blank seed 0) are invalid; wherever the strict parse is valid it agrees with constrained scoring, for the base and every tuned checkpoint in this held-out real-image audit (Table 13). On the 1,222 option-shifted items, the modality-macro accuracy change is −1.4 to +0.1 pp per arm, but the mapped answer text changes for a modality-macro 14.5–22.6% of items (base 19.5%; Appendix A).

### Pair accuracy relative to the base model

As a six-modality macro average, the base model answers both images correctly for 8.7% of pairs, SFT 5.4% and GRPO 7.0% (independent uniform guessing: 9.8%; Table 1, Fig. 1; descriptive, not evidence of image-blindness). SFT changes this by −3.3 pp [−5.0, −1.8] and GRPO by −1.7 pp [−3.3, −0.1]; GRPO-blank’s change, −1.1 pp [−2.6, +0.4], has an interval that includes zero. Item- or source-level gains are not ruled out. SFT’s any-switch rate falls (−7.9 pp [−10.7, −5.1]); GRPO’s change is +0.0 pp [−2.8, +2.8].

**Fig. 1.**
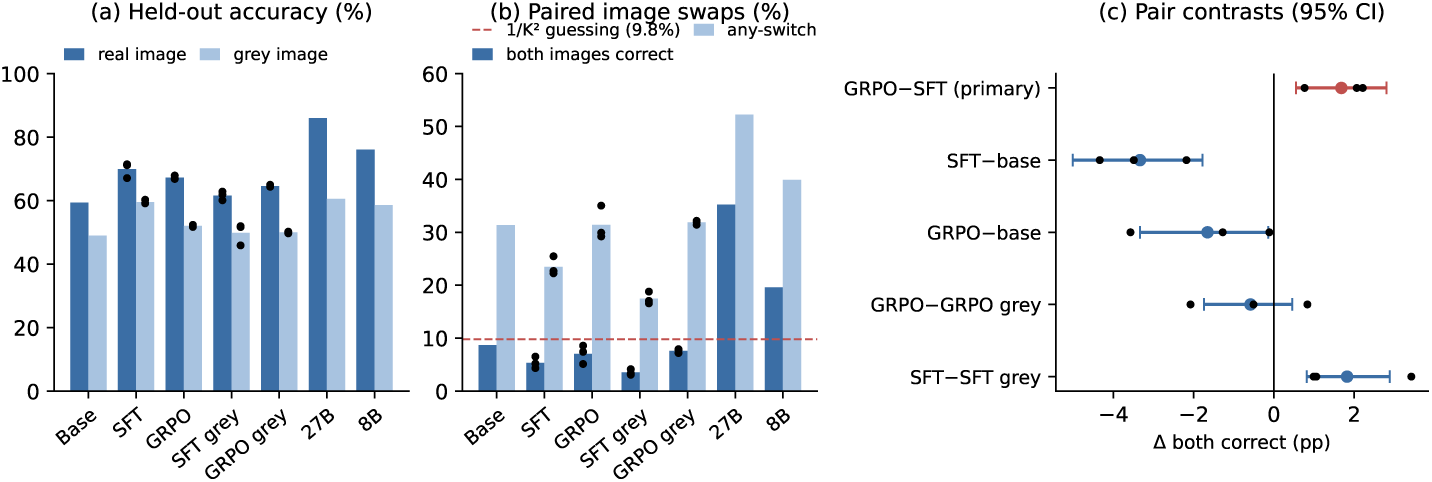
(a) Held-out accuracy (%, macro over six modalities) with the real and a grey test image. (b) Paired image swaps (%): both images correct (primary) and any-switch (answer differs; not a correctness measure). Dashed (both correct only): independent 1*/K*^2^ guessing (9.8%); a deterministic image-blind predictor scores 0. (c) Pair contrasts in percentage points (pp) with 95% CIs conditional on the checkpoints and pair set; black dots: per-seed contrasts. SFT/GRPO grey: trained on grey images. 8B, 27B: Qwen3-VL-8B and Qwen3.6-27B without study-specific tuning. Dots in (a, b): seeds; the base is one untuned checkpoint.

**Table 1.** Paired image swaps, macro over six held-out modalities (%), constrained scoring, epoch 2. Tuned arms: mean±sd over three seeds; base and Qwen3 rows: one checkpoint. Both correct is the primary endpoint (1*/K*^2^ guessing: 9.8%; deterministic image-blind predictor: 0). X-Ray both: in-modality pairs, descriptive.

| model | *A* acc. | *B* acc. | **both correct** | any-switch | wrong-switch | X-Ray both |
|---|---|---|---|---|---|---|
| Base 3B (zero-shot) | 43.3 | 39.9 | 8.7 | 31.4 | 22.7 | 5.7 |
| SFT | 52.0±1.5 | 27.7±0.3 | 5.4±0.9 | 23.5±1.4 | 18.1±0.8 | 57.4 |
| GRPO | 43.1±0.3 | 35.1±1.2 | 7.0±1.4 | 31.4±2.6 | 24.4±1.6 | 8.7 |
| SFT-blank | 46.0±2.8 | 27.7±2.5 | 3.5±0.4 | 17.5±1.0 | 13.9±0.5 | 1.4 |
| GRPO-blank | 42.9±0.1 | 37.3±0.1 | 7.6±0.3 | 31.9±0.3 | 24.3±0.0 | 11.2 |
| Qwen3.6-27B (zero-shot) | 70.0 | 56.8 | 35.2 | 52.2 | 17.0 | 51.6 |
| Qwen3-VL-8B (zero-shot) | 65.2 | 41.7 | 19.6 | 39.9 | 20.4 | 35.2 |

SFT raises accuracy on *A*, the image the question was written for (43.3% to 52.0%), and lowers it on *B* (39.9% to 27.7%; per-modality values in Table 20). Under an identical grey image on both sides (Table 21), every checkpoint tested (base and the 12 selected tuned checkpoints) gives the same answer to both prompts and scores 0 both correct. In that control SFT selects the original key more often than the base (49.0% vs. 38.7%) and GRPO 42.3%. This is consistent with a contribution from prompt priors; it does not separate option position from wording or explain the real-image asymmetry.

### GRPO versus SFT

The primary contrast is +1.7 pp [+0.6, +2.8], with per-seed contrasts +2.1, +0.8, +2.2. It is positive at epoch 1 (+2.3 pp [+1.3, +3.3]), under lenient scoring (+1.7), for every learning-rate combination (Table 18: +1.7 to +3.5), and in every leave-one-modality-out estimate (+0.2 to +2.2). Under the original weights, the fixed-weight decomposition 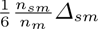 over source *s* and modality *m* (Table 9) sums to +1.68 pp: ISIC 2020 [16] contributes +1.65 pp (+18.5 pp within source, 214 pairs) and all other cells together +0.03 pp. Deleting a source instead changes weights and coverage (Table 14): without ISIC 2020 the estimate is −0.1 pp [−1.3, +1.1]; without RadImageNet, which removes all MR and Ultrasound pairs and most CT pairs, it is −0.1 pp [−3.8, +2.6]. In ISIC 2020 every pair has a benign *A* and a malignant *B*; averaged over seeds, SFT predicts benign on 100.0% of anchor entries and 99.5% of donor entries, while GRPO predicts malignant on 36% of donor and 30% of anchor entries (Table 10; one direction only). On two alternative random draws the contrast is +2.0 and +2.2 pp, and +2.2 pp [+1.0, +3.3] on a construction with no path reuse (1317 pairs; fewer in CT, Dermoscopy, Fundus, MR, Microscopy) (Table 15); ISIC 2020 contributes +1.21–+1.54 pp of these, the remainder +0.48–+0.96 pp (Table 11). GRPO switches more often than SFT (+7.9 pp [+5.8, +10.0]; not a correctness measure).

### Real versus grey training images

On both correct, GRPO minus GRPO-blank is −0.6 pp [−1.7, +0.5] at the selected rates and +0.1 pp [−0.8, +1.0] and +0.2 pp [−0.9, +1.2] at matched rates (10^−5^, 3×10^−5^); SFT minus SFT-blank is +1.8 pp [+0.8, +2.9]. On ordinary transfer, GRPO scores 67.2% and GRPO-blank 64.5%. Grey training also changes geometry and reward signal, so this control does not explain the GRPO–SFT difference; we do not interpret an interaction.

### Reward signal

Among logged batches, the mean fraction of GRPO groups with any reward variance was at most 0.09 in every window after update 50 (Table 22); per selected run, nonzero-advantage completion tokens number 4,552 against 16,000 SFT target tokens (Appendix C). These are signal counts, not a matched optimizer dose.

## 7 Discussion and Limitations

Neither real-image recipe raised macro pair accuracy above the base, and image dependence measured with dataset labels is not diagnostic evidence use [27,8].

### Limitations

One 3B model family, one training modality, a frozen vision tower and answer-only training; free-text reasoning GRPO is not tested, and we compare implemented recipes, not objectives. Three seeds per arm; intervals condition on the checkpoints and the realized pair set. Pair keys are source-dataset labels and the audit was small and non-clinical. Grey images are out of distribution and change geometry. Decoding kept the default repetition penalty. The interval procedure and tie rule were fixed after interim results were inspected.

## 8 Conclusion

Answer-only GRPO was 2.7 pp below answer-only SFT in ordinary held-out accuracy but +1.7 pp [+0.6, +2.8] above it on paired image swaps, where both scored below the untuned base. The contrast was positive for all three tested seed IDs and in two random redraws and one no-path-reuse construction, using the same checkpoints and source pools. In the original draw, ISIC 2020 contributed +1.65 of +1.68 pp under the original weights; the other cells netted +0.03 pp. The reweighted estimate was −0.1 pp without ISIC 2020 and −0.1 pp without RadImageNet (which also removes all MR and ultrasound pairs). Visual generalization claims should use a test that one deterministic answer cannot pass on both sides, with the untuned base as comparator.

### Use of AI tools

AI assistants were used in this work. Claude (Anthropic) was used to write and run the training, evaluation and analysis code and to draft and edit the manuscript text. GPT (OpenAI) was used to critique drafts of the study design and manuscript. The full analysis was re-run from the per-item predictions, every reference was checked against its published source, and the authors take full responsibility for the content.

## Data Availability

All datasets used are publicly available: the open-access subset of OmniMedVQA and the Med-R1 cross-modality split files. Code, paired-swap and split files, and per-item model predictions produced in the present study are available upon reasonable request to the authors.

https://huggingface.co/datasets/foreverbeliever/OmniMedVQA

### A Implementation Details and Checks

#### Prompt and target

The user turn holds the image, the question, a line “Options: A) text B) text …” and “Answer with the option letter only.”; the chat template ends with <|im_start|>assistant\n. The SFT target is the letter followed by <|im_end|> (ids e.g. 33, 151645). The letters A–F are single tokens (ids 32–37) in isolation and after the assistant header ([151644, 77091, 198, 33, 151645]).

#### Executable checks

(tests/test_scoring.py; 31 checks, all pass). The GRPO reward, moved verbatim into a function used by the training script, is checked on raw sampled id sequences: letter+end (1), letter+end+padding (1), wrong letter (0), no end token (0), leading space or trailing newline before the end token (1), “B.” (0), the option word (0) and “BB” (0). Strict parsing accepts only a single valid letter with surrounding whitespace; lenient parsing additionally accepts an answer tag, a standalone letter or a unique option text. For an all-zero-signal step we replicate the training-loop order (zero_grad(set_to_none=True), no backward, clipping, step) and verify that all gradients are None, parameters and Adam step counts are unchanged, and the scheduler advances.

#### Decoding and scoring audit

Evaluation calls generate with do_sample=False, temperature/top-*p*/top-*k* unset, at most 8 new tokens, stop ids 151645 (end of turn) and 151643 (end of text), pad 151643. The model’s generation_config also sets repetition_penalty=1.05, which we did not override; it rescales the scores of tokens already in the prompt, and constrained scoring reads the first-step *processed* scores. A bare option-letter token occurs in the prompt of 45 held-out transfer items, no held-out pair prompt (0) and 85 training prompts (GRPO sampling used the same setting); excluding those transfer items changes GRPO−SFT accuracy to −2.8 pp, and the primary contrast is unaffected. Every question has *K* ∈ {2, 3, 4} options lettered A–D, and the number of scored letters equals *K* for every record. All 1,679 pairs have the same question and ordered options on both sides, two distinct gold letters, both inside the option set, and two distinct paths (all). Table 13 gives the real-image counts per checkpoint (per modality in the release). Means±sd use the population sd over three seeds; SFT-blank’s sd is 1.13 (constrained) and 1.16 (strict). Option shifts (1,222 held-out items, macro per checkpoint, seed-averaged): accuracy change base 0.0, SFT −0.4, GRPO +0.1, SFT-blank −1.4, GRPO-blank −0.3 pp; mapped answer-text changes 19.5, 19.5, 17.0, 22.6, 14.5%. Transfer intervals resample path clusters within modality with all their questions, using an advancing NumPy seed-1 RNG for simple contrasts and seed 2, reset per real/grey gain difference.

#### Reference checkpoints

Qwen3-VL-8B-Instruct and Qwen3.6-27B-FP8 are run in vLLM with their own chat templates (enable_thinking=False), the same question text and pixel cap, greedy decoding of at most 8 tokens for strict scoring, and a one-token decode restricted to the valid letters (allowed_token_ids) for constrained scoring.

#### Example pair (Dermoscopy, ISIC 2020)

Both sides ask “Is the anomaly depicted in this image categorized as benign or malignant?” with options A) Benign image. and B) Malignant. *A* is labelled benign, *B* malignant; a pair counts only if the model answers A on the first image and B on the second.

#### Grey images

Grey inputs are 448×448 RGB images at value 128, processed by the same pipeline as real images; their visual token grid is fixed but generally differs from that of the real image.

**Table 2.** Disposition of planned items that changed or were not run.

| planned item | disposition |
|---|---|
| GPU-hour-matched SFT checkpoints (1×/2×/3× exposure) | not run; all arms train 2 epochs, compared at matched nominal ex-posure |
| GRPO with free-text rea-soning (“if budget”) | not run |
| random other-image condi-tion | run for every checkpoint; held-out accuracy: base 52.6, SFT 64.1, GRPO 60.7, SFT-blank 57.2, GRPO-blank 57.8% |
| 100-pair option-string check | replaced by an automatic rule (skip questions with repeated option texts) and the 20-pair rubric audit |
| pair audit after mid-project review | done before final tables: 20 combinations as text, 20 pairs visually |
| clustering unit | changed from source image to connected component at the mid-project lock |

### B Pair Construction Details

An image is identified by its release-relative path at every step (anchor selection, train/validation membership, graph vertices, path reuse). Anchors are Med-R1 test questions in file order; the anchor for a path is its first question that forms a pair, so each path anchors at most once. Excluded are question types outside diagnosis, anatomy, grading and biological attributes; questions with repeated (lowercased) option texts; X-Ray anchors whose path is in our training or validation set; and five source/question-type combinations in which an image has two labels for one question type (ISBI2016 and MHSMA diagnosis; Pulmonary Chest Shenzhen anatomy; SARS-CoV-2 CT-scan anatomy and diagnosis). The donor bank lists, per modality, source, question type and lowercased label, the paths of all questions with that label (so repeated paths appear repeatedly); X-Ray donors must be test images not near-duplicating our training or validation images, and no donor is a training or validation path. For an anchor with key *a*, one distractor option *b* ≠ *a* that has a bank entry other than *A*’s path is drawn uniformly, then one bank entry; if it is byte-identical to *A* the anchor is skipped (no redraw). *B* keeps the anchor’s question and ordered options; its key is *b*. Per modality the successful anchors are shuffled and the first 400 kept. One Python random.Random stream (seed 0, continuing after the split sampling) drives the original draw; redraws use seeds 1001 and 1002; the *no-path-reuse* construction (seed 1003) skips any path already used in either role, reserving paths before the cap. Counts per draw are in Tables 7–12.

### C Reward Signal, Agreement and Reference Checkpoints

#### Agreement with the base model

On held-out real-image questions, top-1 constrained answers agree with the base model’s for 75.0% of items under GRPO and 67.6% under SFT; GRPO’s option distributions are sharper (entropy 0.11 vs. 0.25 nats; KL in Table 19); higher top-1 agreement and higher KL coexist, so neither alone shows less drift.

#### Reward signal

Logged at updates 1, 10, 20, …, 500, the mean fraction of groups with any reward variance is 0.22–0.62 over updates 1–50 and at most 0.09 in every later window, in every GRPO and GRPO-blank run (Table 22). A batch with no such group makes no backward call, but the optimizer and scheduler calls still run; by code inspection plus a unit test of optimizer behaviour, AdamW then leaves weights and step counts unchanged while the schedule advances (Appendix A). Per selected run (mean over seeds), 20–29% of logged GRPO batches (GRPO-blank: 35–41%) had any signal, and nonzero-advantage completion tokens over all updates number 4,552 (GRPO-blank 11,299) against 16,000 SFT target tokens. These are signal counts, not a matched optimizer dose.

#### Larger, newer checkpoints

With no study-specific tuning (Appendix A), Qwen3-VL-8B [4] reaches 76.0% held-out accuracy and 19.6% both correct, and Qwen3.6-27B [15] 86.0% and 35.2%. These are reference points, not a scaling result (data and post-training also differ); the tested 3B checkpoints score below these newer references.

### D Leakage Matrix and Hash Spot Check

**Table 3.** Overlap of query pools (rows) with reference pools: questions and unique images with an exact (MD5) or inclusive (exact or pHash Hamming ≤ 4) match. “orig” pools are Med-R1’s splits; study pools are after our deduplication. Same-pool cells are not computed.

| query pool | reference pool | questions | images | exact q/img | inclusive q/img |
|---|---|---|---|---|---|
| orig X-Ray test | orig X-Ray train | 1,615 | 1,535 | 634/609 | 676/649 |
| orig held-out test | orig X-Ray train | 15,199 | 15,004 | 0/0 | 2/2 |
| study transfer | study train | 6,400 | 6,276 | 0/0 | 0/0 |
| study transfer | study val | 6,400 | 6,276 | 0/0 | 0/0 |
| study val | study train | 400 | 328 | 0/0 | 0/0 |
| study transfer | orig X-Ray train | 6,400 | 6,276 | 0/0 | 0/0 |
| pair anchors A | study train | 1,679 | 1,679 | 0/0 | 2/2 |
| pair anchors A | study val | 1,679 | 1,679 | 0/0 | 0/0 |
| pair donors B | study train | 1,679 | 1,278 | 0/0 | 0/0 |
| pair donors B | study val | 1,679 | 1,278 | 0/0 | 0/0 |
| pair anchors A | orig X-Ray train | 1,679 | 1,679 | 8/8 | 9/9 |
| pair donors B | orig X-Ray train | 1,679 | 1,278 | 4/3 | 7/5 |

**Fig. 2.**
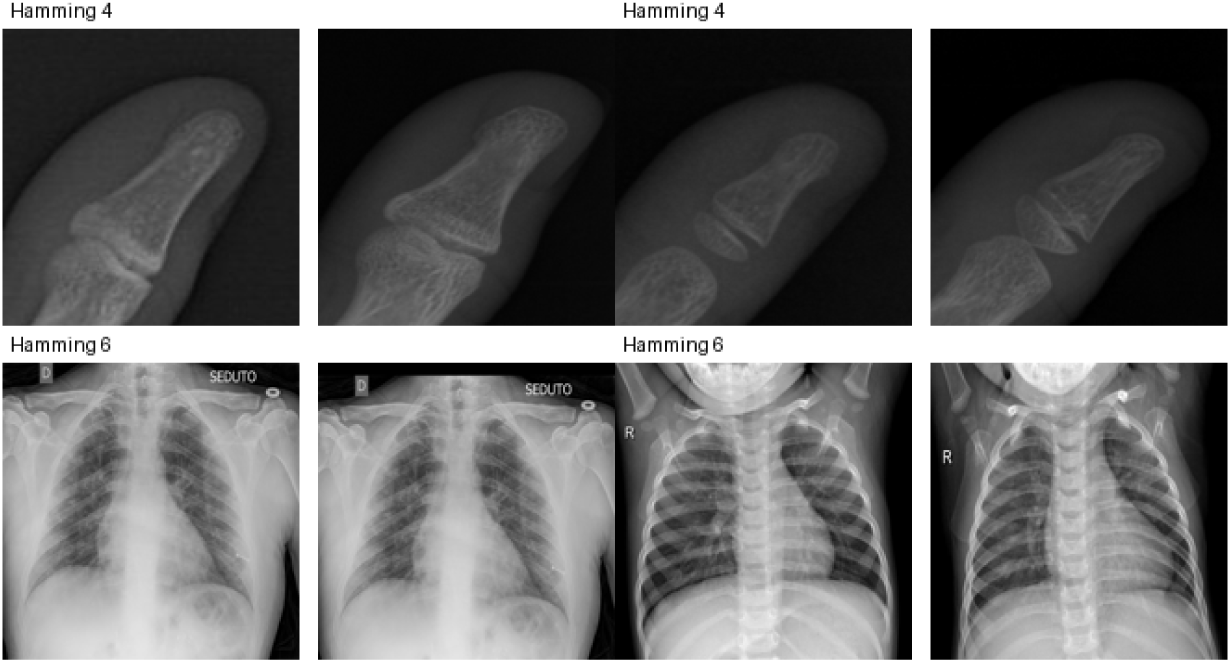
Each adjacent pair: an X-Ray test image (left of the pair) and its nearest original-training image (right) at pHash Hamming distance 4 (inside the cutoff) and 6 (outside); no pair occurs at 3 or 5. At distance 4 the pairs are distinct but near-identical finger-joint crops, so the cutoff also removes look-alikes; at distance 6 one pair may be a repeated acquisition (patient identity unavailable), so the cutoff need not catch every re-acquisition. Minimum distances are even in this range (none at 3 or 5).

### E Supplementary Tables

**Table 4.** Residual overlap of the original pairs with study training/validation: pHash ≤ 4 on the stored (resized) study copies; exact MD5 matches (none) come from the release-resolution matrix (Table 3). In draws 1–3, 1,025/1,000/1,104 pair paths are not stored locally and were not hashed (none is a study training or validation path). Removing every pair with a flagged side leaves the 1,536 held-out pairs and the primary contrast (+1.7 pp [+0.6, +2.8]) unchanged. Near-matches at distance 5–6 (33 sides, all X-Ray, cross-source) are in the release. Path components and pair accounting for every draw are in Table 12.

| pair | modality | side | reference pool | min. pHash | in primary |
|---|---|---|---|---|---|
| X-Ray-0 | X-Ray | A | study train | 4 | no (descriptive) |
| X-Ray-3 | X-Ray | A | study train | 0 | no (descriptive) |

**Table 5.**
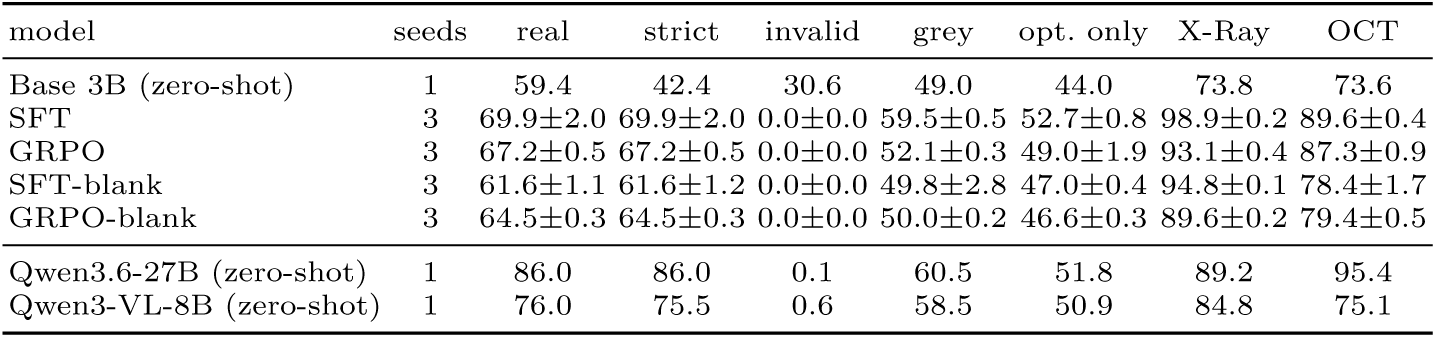
Held-out transfer accuracy (%), macro over six source-disjoint modalities, epoch 2, constrained scoring unless stated. Tuned arms: mean±sd over three seeds (checkpoints); base and Qwen3 rows: one untuned checkpoint. Each modality has 800 items. Strict: exact single-letter generation. Invalid: % of generations that are not a single valid letter (SFT-blank rounds to 0.0 but has 5 invalid generations, all seed 0; Table 13). Grey: grey image instead of the real one. Opt. only: question removed, grey image. X-Ray: in-modality test after deduplication. OCT: shared source with X-Ray.

| model | seeds | real | strict | invalid | grey | opt. only | X-Ray | OCT |
|---|---|---|---|---|---|---|---|---|
| Base 3B (zero-shot) | 1 | 59.4 | 42.4 | 30.6 | 49.0 | 44.0 | 73.8 | 73.6 |
| SFT | 3 | 69.9±2.0 | 69.9±2.0 | 0.0±0.0 | 59.5±0.5 | 52.7±0.8 | 98.9±0.2 | 89.6±0.4 |
| GRPO | 3 | 67.2±0.5 | 67.2±0.5 | 0.0±0.0 | 52.1±0.3 | 49.0±1.9 | 93.1±0.4 | 87.3±0.9 |
| SFT-blank | 3 | 61.6±1.1 | 61.6±1.2 | 0.0±0.0 | 49.8±2.8 | 47.0±0.4 | 94.8±0.1 | 78.4±1.7 |
| GRPO-blank | 3 | 64.5±0.3 | 64.5±0.3 | 0.0±0.0 | 50.0±0.2 | 46.6±0.3 | 89.6±0.2 | 79.4±0.5 |
| Qwen3.6-27B (zero-shot) | 1 | 86.0 | 86.0 | 0.1 | 60.5 | 51.8 | 89.2 | 95.4 |
| Qwen3-VL-8B (zero-shot) | 1 | 76.0 | 75.5 | 0.6 | 58.5 | 50.9 | 84.8 | 75.1 |

**Table 6.** Contrasts on held-out pairs (pp; both correct unless stated). Intervals: cluster-bootstrap 95% CIs conditional on the checkpoints and pair set. Per seed: contrasts paired by seed ID (the single base checkpoint reused). LOMO: leave-one-modality-out range of the point estimate.

| contrast (both correct unless stated) | estimate [95% CI] | per seed | LOMO min/max |
|---|---|---|---|
| *Primary contrast: epoch 2, constrained scoring* |  |  |  |
| GRPO − SFT | +1.7 [+0.6, +2.8] | +2.1, +0.8, +2.2 | +0.2 / +2.2 |
| *Exploratory (unadjusted)* |  |  |  |
| GRPO − SFT, epoch 1 | +2.3 [+1.3, +3.3] | +3.5, +1.6, +1.8 | +1.1 / +2.9 |
| GRPO − SFT, lenient generation scoring | +1.7 [+0.6, +2.8] | +2.1, +0.8, +2.2 | +0.2 / +2.2 |
| GRPO − SFT, any-switch | +7.9 [+5.8, +10.0] | +9.6, +6.5, +7.7 | +5.5 / +9.6 |
| GRPO − GRPO-blank | −0.6 [−1.7, +0.5] | +0.8, -2.1, -0.5 | -1.1 / -0.0 |
| SFT − SFT-blank | +1.8 [+0.8, +2.9] | +3.4, +1.0, +1.1 | +1.0 / +2.8 |
| SFT − base | −3.3 [−5.0, −1.8] | -2.2, -4.3, -3.5 | -3.8 / -2.2 |
| SFT − base, any-switch | −7.9 [−10.7, −5.1] | -5.9, -8.7, -9.1 | -9.8 / -5.8 |
| GRPO − base | −1.7 [−3.3, −0.1] | -0.1, -3.6, -1.3 | -2.3 / -1.1 |
| GRPO − base, any-switch | +0.0 [−2.8, +2.8] | +3.7, -2.2, -1.4 | -1.7 / +1.0 |
| SFT-blank − base | −5.2 [−6.9, −3.5] | -5.6, -5.3, -4.6 | -6.5 / -3.9 |
| SFT-blank − base, any-switch | −13.9 [−16.9, −11.1] | -14.8, -14.3, -12.6 | -16.9 / -11.4 |
| GRPO-blank − base | −1.1 [−2.6, +0.4] | -0.9, -1.5, -0.8 | -1.8 / -0.3 |
| GRPO-blank − base, any-switch | +0.5 [−2.3, +3.3] | +0.7, +0.1, +0.8 | -0.7 / +2.1 |

**Table 7.** Pair provenance per modality, original draw. Pre-cap anchors: anchors that formed a pair before the 400-pair cap. Donors test/train split: unique donor images from Med-R1’s test vs. training split. In transfer sample: unique anchor / donor images that also occur in the 800-question transfer sample. Reused donors: donors serving more than one anchor (maximum uses). Both roles: images that are an anchor in one pair and a donor in another.

| modality | pre-cap anchors | retained | images | donors test/train split | in transfer sample A/B | reused donors (max) | both roles |
|---|---|---|---|---|---|---|---|
| CT | 79 | 79 | 155 | 20/56 | 24/3 | 3 (2) | 0 |
| Dermoscopy | 418 | 400 | 643 | 67/184 | 254/37 | 89 (6) | 8 |
| Fundus | 166 | 166 | 292 | 33/115 | 115/20 | 16 (3) | 22 |
| MR | 656 | 400 | 609 | 39/173 | 47/4 | 96 (8) | 3 |
| Microscopy | 91 | 91 | 172 | 19/67 | 70/11 | 5 (2) | 5 |
| Ultrasound | 1019 | 400 | 763 | 75/310 | 166/33 | 15 (2) | 22 |
| OCT | 21 | 21 | 40 | 8/11 | 21/8 | 2 (2) | 0 |
| X-Ray | 122 | 122 | 189 | 101/0 | 98/85 | 19 (3) | 34 |

**Table 8.** Pairs by modality, source and question type, with the number of distinct key classes used and the option count *K*.

| modality | source | question type | pairs | key classes | options per question (pairs) |
|---|---|---|---|---|---|
| CT | Chest CT Scan | Lesion Grading | 11 | 2 | *K*=4 (11) |
| CT | RadImageNet | Disease Diagnosis | 68 | 6 | *K*=4 (68) |
| Dermoscopy | Fitzpatrick 17k | Disease Diagnosis | 18 | 2 | *K*=4 (18) |
| Dermoscopy | ISIC2018 | Disease Diagnosis | 20 | 6 | *K*=4 (20) |
| Dermoscopy | ISIC2019 | Disease Diagnosis | 105 | 7 | *K*=4 (105) |
| Dermoscopy | ISIC2020 | Disease Diagnosis | 214 | 2 | *K*=2 (214) |
| Dermoscopy | Monkeypox Skin Image 2022 | Disease Diagnosis | 25 | 5 | *K*=4 (25) |
| Dermoscopy | PAD-UFES-20 | Disease Diagnosis | 18 | 4 | *K*=4 (18) |
| Fundus | DRIMDB | Lesion Grading | 20 | 3 | *K*=3 (20) |
| Fundus | Diabetic Retinopathy | Lesion Grading | 43 | 2 | *K*=4 (43) |
| Fundus | JSIEC | Disease Diagnosis | 8 | 9 | *K*=4 (8) |
| Fundus | OLIVES | Anatomy Identification | 95 | 2 | *K*=2 (95) |
| MR | RadImageNet | Disease Diagnosis | 400 | 22 | *K*=4 (400) |
| Microscopy | Blood Cell | Anatomy Identification | 67 | 4 | *K*=4 (67) |
| Microscopy | BreakHis | Disease Diagnosis | 10 | 2 | *K*=4 (10) |
| Microscopy | CRC100k | Anatomy Identification | 14 | 3 | *K*=4 (14) |
| OCT | Retinal OCT-C8 | Disease Diagnosis | 21 | 3 | *K*=4 (21) |
| Ultrasound | RadImageNet | Anatomy Identification | 400 | 14 | *K*=4 (400) |
| X-Ray | Chest X-Ray PA | Disease Diagnosis | 11 | 2 | *K*=4 (11) |
| X-Ray | RUS CHN | Anatomy Identification | 111 | 9 | *K*=4 (111) |

**Table 9.** Fixed-weight decomposition of the primary contrast: within-cell GRPO−SFT both correct (*Δ_sm_*, pp, seed-averaged) and contribution 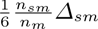; contributions sum to the primary estimate.

| modality | source | pairs | within-source GRPO−SFT | contribution |
|---|---|---|---|---|
| Dermoscopy | ISIC2020 | 214 | +18.5 | +1.65 |
| MR | RadImageNet | 400 | +2.8 | +0.47 |
| Fundus | OLIVES | 95 | -2.8 | -0.27 |
| CT | Chest CT Scan | 11 | -9.1 | -0.21 |
| Dermoscopy | ISIC2019 | 105 | -4.1 | -0.18 |
| Fundus | DRIMDB | 20 | +5.0 | +0.10 |
| Ultrasound | RadImageNet | 400 | -0.5 | -0.08 |
| Dermoscopy | PAD-UFES-20 | 18 | +11.1 | +0.08 |
| CT | RadImageNet | 68 | +0.5 | +0.07 |
| Microscopy | CRC100k | 14 | +2.4 | +0.06 |
| Fundus | Diabetic Retinopathy | 43 | +0.8 | +0.03 |
| Fundus | JSIEC | 8 | -4.2 | -0.03 |
| Dermoscopy | Fitzpatrick 17k | 18 | +1.9 | +0.01 |
| Dermoscopy | ISIC2018 | 20 | -1.7 | -0.01 |
| Dermoscopy | Monkeypox Skin Image 2022 | 25 | -1.3 | -0.01 |
| Microscopy | Blood Cell | 67 | +0.0 | +0.00 |
| Microscopy | BreakHis | 10 | +0.0 | +0.00 |
| total |  |  |  | +1.68 |

**Table 10.** ISIC 2020, original draw: all 214 pairs (88 path components) have a benign *A* and a malignant *B*; the gold letter of *A* is A in 101 and B in 113 pairs. Accuracy (%, seed means; entries count repeated donors); GRPO−SFT row in pp, 2,000 percentile bootstrap draws over the components, carrying all their pairs.

| model | acc. on *A* (benign) | acc. on *B* (malignant) | both correct |
|---|---|---|---|
| base (untuned) | 27.6 | 76.6 | 16.4 |
| SFT (3 seeds) | 100.0 | 0.5 | 0.5 |
| GRPO (3 seeds) | 70.4 | 35.8 | 19.0 |
| GRPO−SFT |  |  | +18.5 [+13.3, +23.9] |

**Table 11.** ISIC 2020 in every draw: total held-out GRPO−SFT (pp), ISIC 2020 pairs, within-source contrast, fixed-weight contribution *n*_ISIC_*Δ*_ISIC_/(*Mn*_Derm_) with *M* =6, and remainder.

| draw | GRPO−SFT (pp) | ISIC 2020 pairs | within ISIC 2020 | ISIC contribution | remainder |
|---|---|---|---|---|---|
| 0 (original) | +1.68 | 214 | +18.5 | +1.65 | +0.03 |
| 1 (redraw) | +2.02 | 217 | +17.1 | +1.54 | +0.48 |
| 2 (redraw) | +2.17 | 216 | +17.1 | +1.54 | +0.63 |
| 3 (no path reuse) | +2.17 | 105 | +19.4 | +1.21 | +0.96 |

**Table 12.** Pair accounting by draw and held-out modality: anchors that formed a pair before the cap, retained pairs, path components, share of pairs that are singleton components, and gold-letter frequencies of *A* and *B*. All six modalities enter the macro in every draw.

| draw | modality | pre-cap anchors | retained | components | singleton % | A keys A/B/C/D | B keys A/B/C/D |
|---|---|---|---|---|---|---|---|
| 0 (original) | CT | 79 | 79 | 76 | 92 | 14/19/21/25 | 25/18/16/20 |
|  | Dermoscopy | 418 | 400 | 243 | 38 | 143/162/45/50 | 168/151/47/34 |
|  | Fundus | 166 | 166 | 126 | 59 | 70/57/23/16 | 67/82/13/4 |
|  | MR | 656 | 400 | 209 | 28 | 94/100/107/99 | 112/94/99/95 |
|  | Microscopy | 91 | 91 | 81 | 79 | 24/18/19/30 | 18/28/24/21 |
|  | Ultrasound | 1019 | 400 | 363 | 82 | 104/102/98/96 | 99/90/93/118 |
| 1 (redraw) | CT | 79 | 79 | 72 | 82 | 14/19/21/25 | 25/18/16/20 |
|  | Dermoscopy | 418 | 400 | 238 | 36 | 140/165/48/47 | 168/146/46/40 |
|  | Fundus | 166 | 166 | 125 | 59 | 70/57/23/16 | 71/77/14/4 |
|  | MR | 656 | 400 | 212 | 27 | 103/105/100/92 | 116/101/91/92 |
|  | Microscopy | 91 | 91 | 87 | 91 | 24/18/19/30 | 19/27/26/19 |
|  | Ultrasound | 1019 | 400 | 359 | 81 | 105/100/99/96 | 117/80/85/118 |
| 2 (redraw) | CT | 79 | 79 | 73 | 87 | 14/19/21/25 | 25/18/16/20 |
|  | Dermoscopy | 418 | 400 | 240 | 37 | 139/166/46/49 | 168/146/50/36 |
|  | Fundus | 166 | 166 | 123 | 55 | 70/57/23/16 | 68/80/14/4 |
|  | MR | 656 | 400 | 209 | 28 | 93/108/103/96 | 114/91/98/97 |
|  | Microscopy | 91 | 91 | 86 | 89 | 24/18/19/30 | 21/26/23/21 |
|  | Ultrasound | 1019 | 400 | 364 | 83 | 110/89/98/103 | 107/87/91/115 |
| 3 (no path reuse) | CT | 78 | 78 | 78 | 100 | 13/19/21/25 | 25/18/15/20 |
|  | Dermoscopy | 281 | 281 | 281 | 100 | 88/105/41/47 | 103/97/50/31 |
|  | Fundus | 148 | 148 | 148 | 100 | 60/49/23/16 | 61/71/12/4 |
|  | MR | 322 | 322 | 322 | 100 | 71/107/69/75 | 86/70/81/85 |
|  | Microscopy | 88 | 88 | 88 | 100 | 23/17/19/29 | 20/25/21/22 |
|  | Ultrasound | 958 | 400 | 400 | 100 | 88/99/111/102 | 110/81/84/125 |

**Table 13.** Scoring audit, held-out real-image condition (six modalities, 800 items each): strict-invalid generations, valid strict answers that disagree with constrained scoring, strict and constrained correct counts, and macro accuracy (%).

| checkpoint | *N* | strict invalid | valid, disagree | strict correct | constr. correct | strict macro | constr. macro |
|---|---|---|---|---|---|---|---|
| base | 4,800 | 1467 | 0 | 2,036 | 2,849 | 42.42 | 59.35 |
| SFT s0 | 4,800 | 0 | 0 | 3,414 | 3,414 | 71.12 | 71.12 |
| SFT s1 | 4,800 | 0 | 0 | 3,219 | 3,219 | 67.06 | 67.06 |
| SFT s2 | 4,800 | 0 | 0 | 3,428 | 3,428 | 71.42 | 71.42 |
| GRPO s0 | 4,800 | 0 | 0 | 3,258 | 3,258 | 67.88 | 67.88 |
| GRPO s1 | 4,800 | 0 | 0 | 3,206 | 3,206 | 66.79 | 66.79 |
| GRPO s2 | 4,800 | 0 | 0 | 3,215 | 3,215 | 66.98 | 66.98 |
| SFT-bl. s0 | 4,800 | 5 | 0 | 2,881 | 2,884 | 60.02 | 60.08 |
| SFT-bl. s1 | 4,800 | 0 | 0 | 3,015 | 3,015 | 62.81 | 62.81 |
| SFT-bl. s2 | 4,800 | 0 | 0 | 2,969 | 2,969 | 61.85 | 61.85 |
| GRPO-bl. s0 | 4,800 | 0 | 0 | 3,118 | 3,118 | 64.96 | 64.96 |
| GRPO-bl. s1 | 4,800 | 0 | 0 | 3,088 | 3,088 | 64.33 | 64.33 |
| GRPO-bl. s2 | 4,800 | 0 | 0 | 3,089 | 3,089 | 64.35 | 64.35 |

**Table 14.**
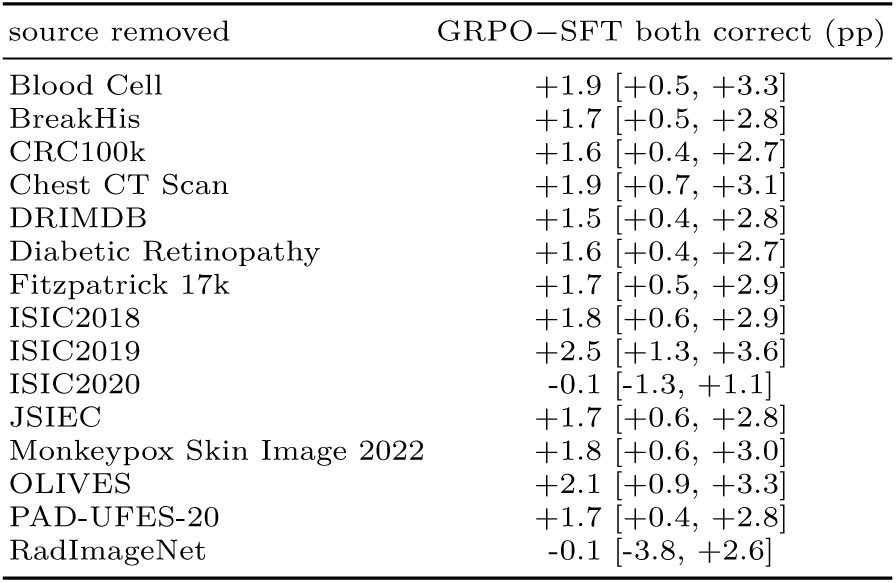
Leave-one-source-out estimates of the primary contrast (95% CIs). Deleting a source changes modality weights and can remove modalities: RadImageNet removes all MR and Ultrasound pairs and 68 of 79 CT pairs.

| source removed | GRPO−SFT both correct (pp) |
|---|---|
| Blood Cell | +1.9 [+0.5, +3.3] |
| BreakHis | +1.7 [+0.5, +2.8] |
| CRC100k | +1.6 [+0.4, +2.7] |
| Chest CT Scan | +1.9 [+0.7, +3.1] |
| DRIMDB | +1.5 [+0.4, +2.8] |
| Diabetic Retinopathy | +1.6 [+0.4, +2.7] |
| Fitzpatrick 17k | +1.7 [+0.5, +2.9] |
| ISIC2018 | +1.8 [+0.6, +2.9] |
| ISIC2019 | +2.5 [+1.3, +3.6] |
| ISIC2020 | -0.1 [-1.3, +1.1] |
| JSIEC | +1.7 [+0.6, +2.8] |
| Monkeypox Skin Image 2022 | +1.8 [+0.6, +3.0] |
| OLIVES | +2.1 [+0.9, +3.3] |
| PAD-UFES-20 | +1.7 [+0.4, +2.8] |
| RadImageNet | -0.1 [-3.8, +2.6] |

**Table 15.** Re-pairing sensitivity. Draw 0 is the original pair set (reproduced byte-for-byte from the raw data); draws 1 and 2 repeat the construction with other seeds; draw 3 (no path reuse) lets each path appear at most once in either role (anchors in file order; byte-identical reuse under different paths not checked). Both correct (%), held-out macro; GRPO−SFT with 95% CI and per-seed values.

| draw | pairs | comp. | base | SFT | GRPO | SFT-bl. | GRPO-bl. | GRPO−SFT [95% CI] | per seed |
|---|---|---|---|---|---|---|---|---|---|
| 0 (original) | 1,536 | 1,098 | 8.7 | 5.4 | 7.0 | 3.5 | 7.6 | +1.7 [+0.6, +2.8] | +2.1, +0.8, +2.2 |
| 1 | 1,536 | 1,093 | 8.0 | 4.7 | 6.7 | 4.0 | 7.5 | +2.0 [+1.1, +3.0] | +2.7, +1.6, +1.7 |
| 2 | 1,536 | 1,095 | 8.9 | 5.0 | 7.2 | 3.4 | 8.3 | +2.2 [+1.1, +3.3] | +2.4, +1.3, +2.8 |
| 3 (no path reuse) | 1,317 | 1,317 | 8.4 | 5.8 | 8.0 | 4.5 | 8.6 | +2.2 [+1.0, +3.3] | +2.9, +2.0, +1.6 |

**Table 16.** Paired held-out transfer contrasts (pp; cluster bootstrap over release-path clusters within modality). Lower block: gain differences (model real − model grey) − (base real − base grey), with per-seed values.

| held-out accuracy contrast | estimate [95% CI] | per seed |
|---|---|---|
| SFT − base, real image | +10.5 [+9.2, +11.9] |  |
| SFT − base, grey image | +10.5 [+9.1, +12.0] |  |
| GRPO − base, real image | +7.9 [+6.7, +9.0] |  |
| GRPO − base, grey image | +3.1 [+1.9, +4.3] |  |
| GRPO − SFT, real image | −2.7 [−3.5, −1.8] |  |
| GRPO − SFT, grey image | −7.5 [−8.4, −6.5] |  |
| SFT-blank − base, real image | +2.2 [+0.7, +3.8] |  |
| GRPO-blank − base, real image | +5.2 [+4.2, +6.2] |  |
| SFT: (real−grey gain) − base's | -0.03 [-1.4, +1.5] | +1.6, -2.4, +0.8 |
| GRPO: (real−grey gain) − base's | +4.76 [+3.4, +6.1] | +5.1, +4.7, +4.4 |
| SFT-blank: (real−grey gain) − base's | +1.37 [-0.1, +2.9] | +3.8, +0.5, -0.2 |
| GRPO-blank: (real−grey gain) − base's | +4.14 [+2.7, +5.5] | +4.4, +4.3, +3.8 |

**Table 17.** Every arm and learning rate (epoch 2): held-out accuracy and both correct (%), mean and per seed. *^∗^*selected rate.

| arm | lr | seeds | held-out acc. (per seed) | both correct (per seed) |
|---|---|---|---|---|
| SFT | 0.0001<sup>*</sup> | 3 | 69.9 (71.1, 67.1, 71.4) | 5.4 (6.5, 4.3, 5.2) |
| SFT | 0.0002 | 3 | 63.7 (61.0, 66.7, 63.4) | 4.2 (5.6, 2.8, 4.3) |
| GRPO | 1e-05 | 3 | 68.7 (68.2, 68.8, 69.0) | 7.7 (8.0, 7.4, 7.8) |
| GRPO | 3e-05<sup>*</sup> | 3 | 67.2 (67.9, 66.8, 67.0) | 7.0 (8.6, 5.1, 7.4) |
| SFT-blank | 0.0001<sup>*</sup> | 3 | 61.6 (60.1, 62.8, 61.9) | 3.5 (3.1, 3.4, 4.1) |
| SFT-blank | 0.0002 | 3 | 61.7 (60.1, 64.7, 60.4) | 2.6 (2.7, 2.5, 2.6) |
| GRPO-blank | 1e-05<sup>*</sup> | 3 | 64.5 (65.0, 64.3, 64.4) | 7.6 (7.7, 7.2, 7.9) |
| GRPO-blank | 3e-05 | 3 | 65.4 (64.3, 66.3, 65.6) | 6.9 (7.5, 6.4, 6.7) |

**Table 18.** Learning-rate sensitivity of the pair contrasts (both correct, epoch 2).

| contrast (both correct) | learning rates | estimate [95% CI] |
|---|---|---|
| GRPO − SFT | 1e-05 / 0.0001 | +2.4 [+1.3, +3.5] |
| GRPO − SFT | 1e-05 / 0.0002 | +3.5 [+2.3, +4.7] |
| GRPO − GRPO-blank | 1e-05 / 1e-05 | +0.1 [−0.8, +1.0] |
| GRPO − SFT | 3e-05 / 0.0001 | +1.7 [+0.6, +2.8] |
| GRPO − SFT | 3e-05 / 0.0002 | +2.8 [+1.7, +4.0] |
| GRPO − GRPO-blank | 3e-05 / 3e-05 | +0.2 [−0.9, +1.2] |
| SFT − SFT-blank | 0.0001 / 0.0001 | +1.8 [+0.8, +2.9] |
| SFT − SFT-blank | 0.0002 / 0.0002 | +1.6 [+0.8, +2.5] |

**Table 19.** Top-1 agreement of constrained answers with the base model (%) and mean KL(base ‖ model) over option distributions, held-out macro.

| model | agree w/ base (real) | KL(base∥model) (real) | agree w/ base (grey) | KL (grey) |
|---|---|---|---|---|
| SFT | 67.6±0.5 | 1.5 | 59.6±2.5 | 1.8 |
| GRPO | 75.0±1.4 | 2.1 | 69.5±1.4 | 2.6 |
| SFT-blank | 54.7±2.0 | 2.3 | 46.3±1.9 | 3.1 |
| GRPO-blank | 83.1±0.2 | 0.7 | 67.3±0.7 | 1.8 |

**Table 20.** Per-modality pairs (epoch 2): pairs, components, largest component, 1*/K*^2^ chance, and both correct (%) with *A*/*B* accuracy in brackets (not shown for the newer reference checkpoints).

|  | CT | Derm. | Fundus | MR | Micr. | US | OCT | X-Ray |
|---|---|---|---|---|---|---|---|---|
| pairs | 79 | 400 | 166 | 400 | 91 | 400 | 21 | 122 |
| components | 76 | 243 | 126 | 209 | 81 | 363 | 19 | 67 |
| max comp. size | 2 | 6 | 6 | 8 | 3 | 4 | 2 | 8 |
| chance (%) | 6.2 | 16.3 | 17.6 | 6.2 | 6.2 | 6.2 | 6.2 | 6.2 |
| Base 3B (zs) | 12.7 (41/46) | 19.2 (47/60) | 7.8 (46/51) | 3.2 (72/8) | 4.4 (23/43) | 4.8 (32/32) | 0.0 (76/19) | 5.7 (37/48) |
| SFT | 8.9 (48/23) | 10.2 (85/19) | 6.2 (50/47) | 1.8 (78/6) | 1.1 (21/44) | 3.9 (31/26) | 1.6 (83/16) | 57.4 (90/65) |
| GRPO | 8.0 (41/31) | 19.4 (68/38) | 5.2 (41/53) | 4.7 (64/15) | 1.5 (20/44) | 3.4 (25/30) | 14.3 (75/37) | 8.7 (53/48) |
| SFT-blank | 3.0 (34/16) | 7.6 (82/19) | 2.2 (48/46) | 4.7 (64/19) | 0.7 (18/43) | 3.0 (29/22) | 4.8 (87/14) | 1.4 (59/36) |
| GRPO-blank | 11.4 (43/34) | 21.7 (54/53) | 3.0 (41/53) | 2.8 (72/9) | 1.5 (20/44) | 5.3 (27/32) | 0.0 (70/19) | 11.2 (47/53) |
| Qwen3.6-27B (zs) | 19.0 | 37.2 | 6.6 | 18.0 | 63.7 | 66.8 | 76.2 | 51.6 |
| Qwen3-VL-8B (zs) | 21.5 | 25.0 | 11.4 | 9.8 | 22.0 | 27.8 | 23.8 | 35.2 |

**Table 21.** Pair prompts with an identical grey image on both sides (base and the 12 selected checkpoints). Identical inputs must give identical answers, so both correct must be 0. Last two columns: how often the model selects the *A* or the *B* key with a fixed grey image.

| model | same answer on *A*,*B* | both correct | picks *A* key | picks *B* key |
|---|---|---|---|---|
| Base 3B (zero-shot) | 100.0 | 0.0 | 38.7 | 32.5 |
| SFT | 100.0±0.0 | 0.0±0.0 | 49.0±2.3 | 23.1±1.5 |
| GRPO | 100.0±0.0 | 0.0±0.0 | 42.3±1.2 | 29.4±0.8 |
| SFT-blank | 100.0±0.0 | 0.0±0.0 | 41.1±3.0 | 26.1±1.2 |
| GRPO-blank | 100.0±0.0 | 0.0±0.0 | 37.9±0.3 | 31.8±0.2 |

**Table 22.** Mean fraction of GRPO groups with nonzero reward variance, by window of updates (logged every 10 updates).

| arm | lr | seed | 1–50 | 51–100 | 101–250 | 251–500 |
|---|---|---|---|---|---|---|
| GRPO | 1e-05 | 0 | 0.406 | 0.037 | 0.013 | 0.007 |
| GRPO | 1e-05 | 1 | 0.552 | 0.025 | 0.025 | 0.022 |
| GRPO | 1e-05 | 2 | 0.427 | 0.087 | 0.042 | 0.025 |
| GRPO | 3e-05 | 0 | 0.219 | 0.025 | 0.021 | 0.013 |
| GRPO | 3e-05 | 1 | 0.271 | 0.000 | 0.008 | 0.013 |
| GRPO | 3e-05 | 2 | 0.292 | 0.025 | 0.017 | 0.007 |
| GRPO-blank | 1e-05 | 0 | 0.604 | 0.013 | 0.037 | 0.013 |
| GRPO-blank | 1e-05 | 1 | 0.562 | 0.050 | 0.025 | 0.020 |
| GRPO-blank | 1e-05 | 2 | 0.625 | 0.025 | 0.025 | 0.013 |
| GRPO-blank | 3e-05 | 0 | 0.438 | 0.075 | 0.008 | 0.005 |
| GRPO-blank | 3e-05 | 1 | 0.385 | 0.013 | 0.017 | 0.007 |
| GRPO-blank | 3e-05 | 2 | 0.344 | 0.000 | 0.013 | 0.013 |

**Table 23.**
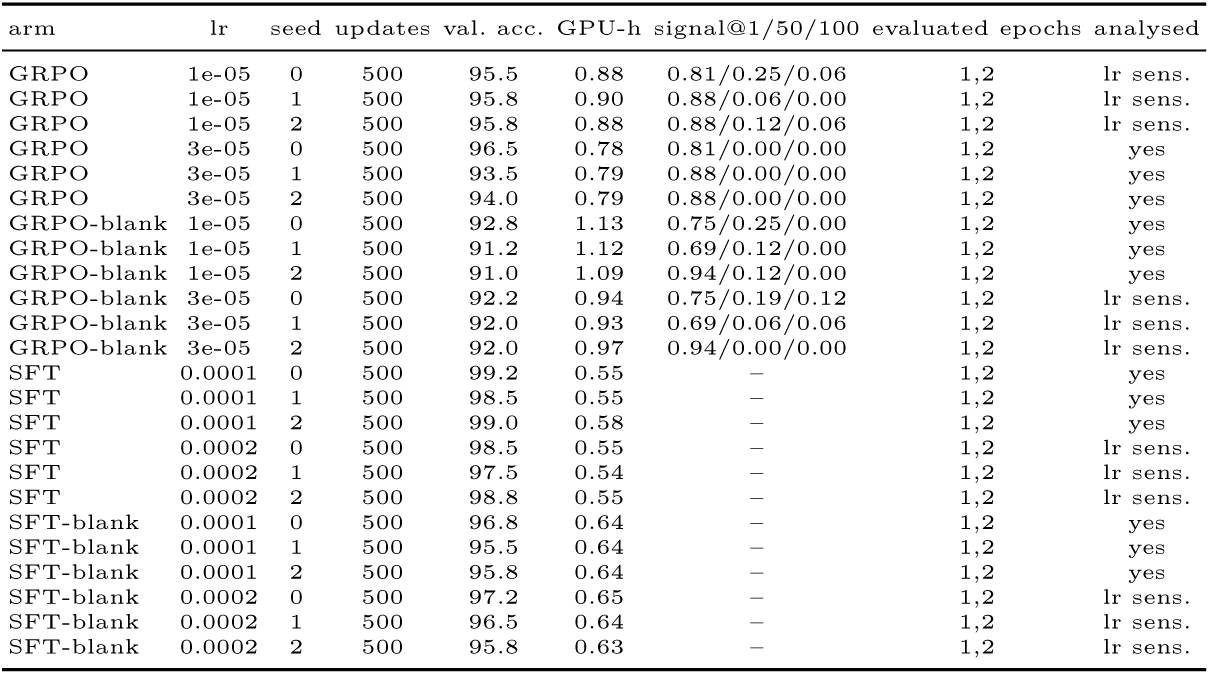
Run manifest. Val. acc.: epoch-2 X-Ray validation accuracy. Signal: fraction of GRPO groups with nonzero reward variance at updates 1/50/100.

| arm | lr | seed | updates | val. acc. | GPU-h | signal@1/50/100 | evaluated epochs | analysed |
|---|---|---|---|---|---|---|---|---|
| GRPO | 1e-05 | 0 | 500 | 95.5 | 0.88 | 0.81/0.25/0.06 | 1,2 | lr sens. |
| GRPO | 1e-05 | 1 | 500 | 95.8 | 0.90 | 0.88/0.06/0.00 | 1,2 | lr sens. |
| GRPO | 1e-05 | 2 | 500 | 95.8 | 0.88 | 0.88/0.12/0.06 | 1,2 | lr sens. |
| GRPO | 3e-05 | 0 | 500 | 96.5 | 0.78 | 0.81/0.00/0.00 | 1,2 | yes |
| GRPO | 3e-05 | 1 | 500 | 93.5 | 0.79 | 0.88/0.00/0.00 | 1,2 | yes |
| GRPO | 3e-05 | 2 | 500 | 94.0 | 0.79 | 0.88/0.00/0.00 | 1,2 | yes |
| GRPO-blank | 1e-05 | 0 | 500 | 92.8 | 1.13 | 0.75/0.25/0.00 | 1,2 | yes |
| GRPO-blank | 1e-05 | 1 | 500 | 91.2 | 1.12 | 0.69/0.12/0.00 | 1,2 | yes |
| GRPO-blank | 1e-05 | 2 | 500 | 91.0 | 1.09 | 0.94/0.12/0.00 | 1,2 | yes |
| GRPO-blank | 3e-05 | 0 | 500 | 92.2 | 0.94 | 0.75/0.19/0.12 | 1,2 | lr sens. |
| GRPO-blank | 3e-05 | 1 | 500 | 92.0 | 0.93 | 0.69/0.06/0.06 | 1,2 | lr sens. |
| GRPO-blank | 3e-05 | 2 | 500 | 92.0 | 0.97 | 0.94/0.00/0.00 | 1,2 | lr sens. |
| SFT | 0.0001 | 0 | 500 | 99.2 | 0.55 | – | 1,2 | yes |
| SFT | 0.0001 | 1 | 500 | 98.5 | 0.55 | – | 1,2 | yes |
| SFT | 0.0001 | 2 | 500 | 99.0 | 0.58 | – | 1,2 | yes |
| SFT | 0.0002 | 0 | 500 | 98.5 | 0.55 | – | 1,2 | lr sens. |
| SFT | 0.0002 | 1 | 500 | 97.5 | 0.54 | – | 1,2 | lr sens. |
| SFT | 0.0002 | 2 | 500 | 98.8 | 0.55 | – | 1,2 | lr sens. |
| SFT-blank | 0.0001 | 0 | 500 | 96.8 | 0.64 | – | 1,2 | yes |
| SFT-blank | 0.0001 | 1 | 500 | 95.5 | 0.64 | – | 1,2 | yes |
| SFT-blank | 0.0001 | 2 | 500 | 95.8 | 0.64 | – | 1,2 | yes |
| SFT-blank | 0.0002 | 0 | 500 | 97.2 | 0.65 | – | 1,2 | lr sens. |
| SFT-blank | 0.0002 | 1 | 500 | 96.5 | 0.64 | – | 1,2 | lr sens. |
| SFT-blank | 0.0002 | 2 | 500 | 95.8 | 0.63 | – | 1,2 | lr sens. |

## References

1. Abbasi, M.H., Nerrise, F., Ghosh, S., Yesiloglu, R., Mao, Y., et al.: NeuroQA: A Large-Scale Image-Grounded Benchmark for 3D Brain MRI Understanding. arXiv preprint arXiv:2605.20525 (2026)

2. Agrawal, A., Batra, D., Parikh, D., Kembhavi, A.: Don’t Just Assume; Look and Answer: Overcoming Priors for Visual Question Answering. In: IEEE Conference on Computer Vision and Pattern Recognition (CVPR) (2018)

3. Bai, S., Chen, K., Liu, X., Wang, J., Ge, W., et al.: Qwen2.5-VL Technical Report. arXiv preprint arXiv:2502.13923 (2025)

4. Bai, S., et al.: Qwen3-VL Technical Report. arXiv preprint arXiv:2511.21631 (2025)

5. Chen, L., Yan, X., Xiao, J., Zhang, H., Pu, S., Zhuang, Y.: Counterfactual Samples Synthesizing for Robust Visual Question Answering. In: Proceedings of the IEEE/CVF Conference on Computer Vision and Pattern Recognition (CVPR). pp. 10800–10809 (2020)

6. Chu, T., Zhai, Y., Yang, J., Tong, S., Xie, S., et al.: SFT Memorizes, RL Generalizes: A Comparative Study of Foundation Model Post-training. In: International Conference on Machine Learning (ICML) (2025)

7. DeepSeek-AI, Guo, D., Yang, D., Zhang, H., Song, J., et al.: DeepSeek-R1: Incentivizing Reasoning Capability in LLMs via Reinforcement Learning. arXiv preprint arXiv:2501.12948 (2025)

8. DeGrave, A.J., Janizek, J.D., Lee, S.I.: AI for radiographic COVID-19 detection selects shortcuts over signal. Nature Machine Intelligence 3, 610–619 (2021)

9. Goyal, Y., Khot, T., Summers-Stay, D., Batra, D., Parikh, D.: Making the V in VQA Matter: Elevating the Role of Image Understanding in Visual Question Answering. In: IEEE Conference on Computer Vision and Pattern Recognition (CVPR) (2017)

10. Hu, E.J., Shen, Y., Wallis, P., Allen-Zhu, Z., Li, Y., Wang, S., Wang, L., Chen, W.: LoRA: Low-Rank Adaptation of Large Language Models. In: International Conference on Learning Representations (ICLR) (2022)

11. Hu, Y., Li, T., Lu, Q., Shao, W., He, J., et al.: OmniMedVQA: A New Large-Scale Comprehensive Evaluation Benchmark for Medical LVLM. In: IEEE/CVF Conference on Computer Vision and Pattern Recognition (CVPR) (2024)

12. Lai, Y., Zhong, J., Li, M., Zhao, S., Li, Y., Psounis, K., Yang, X.: Med-R1: Reinforcement Learning for Generalizable Medical Reasoning in Vision-Language Models. arXiv preprint arXiv:2503.13939 (2025)

13. Liu, Z., Chen, C., Li, W., Qi, P., Pang, T., Du, C., Lee, W.S., Lin, M.: Understanding R1-Zero-Like Training: A Critical Perspective. arXiv preprint arXiv:2503.20783 (2025)

14. Mei, X., Liu, Z., Robson, P.M., Marinelli, B., Huang, M., Doshi, A., Jacobi, A., Cao, C., Link, K.E., Yang, T., et al.: RadImageNet: An Open Radiologic Deep Learning Research Dataset for Effective Transfer Learning. Radiology: Artificial Intelligence 4(5), e210315 (2022)

15. Qwen Team: Qwen3.6-27B model card (2026), https://huggingface.co/Qwen/Qwen3.6-27B, last accessed 2026/12/04

16. Rotemberg, V., Kurtansky, N., Betz-Stablein, B., Caffery, L., Chousakos, E., Codella, N., Combalia, M., Dusza, S., Guitera, P., Gutman, D., et al.: A patient-centric dataset of images and metadata for identifying melanomas using clinical context. Scientific Data 8, 34 (2021)

17. Selvaraju, R.R., Lee, S., Shen, Y., Jin, H., Ghosh, S., Heck, L., Batra, D., Parikh, D.: Taking a HINT: Leveraging Explanations to Make Vision and Language Models More Grounded. In: Proceedings of the IEEE/CVF International Conference on Computer Vision (ICCV). pp. 2591–2600 (2019)

18. Shao, Z., Wang, P., Zhu, Q., Xu, R., Song, J., et al.: DeepSeekMath: Pushing the Limits of Mathematical Reasoning in Open Language Models. arXiv preprint arXiv:2402.03300 (2024)

19. Shin, J., Kim, K.Y., Cho, E., Kim, S.T., Oh, N.: SurgCheck: Do Vision-Language Models Really Look at Images in Surgical VQA? arXiv preprint arXiv:2605.01911 (2026)

20. Su, Y., Choudhuri, A., Gao, Z., Planche, B., Nguyen, V.N., Zheng, M., Shen, Y., Innanje, A., Chen, T., Elhamifar, E., Wu, Z.: MedGRPO: Multi-Task Reinforcement Learning for Heterogeneous Medical Video Understanding. In: Proceedings of the IEEE/CVF Conference on Computer Vision and Pattern Recognition (CVPR). pp. 2788–2798 (2026)

21. Thrush, T., Jiang, R., Bartolo, M., Singh, A., Williams, A., Kiela, D., Ross, C.: Winoground: Probing Vision and Language Models for Visio-Linguistic Compositionality. In: Proceedings of the IEEE/CVF Conference on Computer Vision and Pattern Recognition (CVPR) (2022)

22. Tong, S., Liu, Z., Zhai, Y., Ma, Y., LeCun, Y., Xie, S.: Eyes Wide Shut? Exploring the Visual Shortcomings of Multimodal LLMs. In: Proceedings of the IEEE/CVF Conference on Computer Vision and Pattern Recognition (CVPR) (2024)

23. Wang, B., Zhang, Y., Yu, J., Ong, C.S., Huang, J., et al.: MedQA-MM: Shortcuts Behind Medical Visual Reasoning. arXiv preprint arXiv:2609.03261 (2026)

24. Wang, H., Li, Z.: HalluCXR: Benchmarking and Mitigating Hallucinations in Medical Vision-Language Models for Chest Radiograph Interpretation. arXiv preprint arXiv:2605.20469 (2026)

25. Yu, Q., Zhang, Z., Zhu, R., Yuan, Y., Zuo, X., Yue, Y., et al.: DAPO: An Open-Source LLM Reinforcement Learning System at Scale. arXiv preprint arXiv:2503.14476 (2025)

26. Zafar, A., Murali, L.K., Bharadwaj, S., Vashist, A., Wu, J.: Do Medical Vision Language Models Actually See? A Counterfactual Grounding Framework and Hard-Negative Contrastive Training for Visually-Reliant Medical VLMs. arXiv preprint arXiv:2607.03647 (2026)

27. Zech, J.R., Badgeley, M.A., Liu, M., Costa, A.B., Titano, J.J., Oermann, E.K.: Variable generalization performance of a deep learning model to detect pneumonia in chest radiographs: A cross-sectional study. PLOS Medicine 15(11), e1002683 (2018)

28. Zhu, W., Dong, X., Li, X., Qiu, P., Chen, X., Razi, A., Sotiras, A., Su, Y., Wang, Y.: Toward Effective Reinforcement Learning Fine-Tuning for Medical VQA in Vision-Language Models. arXiv preprint arXiv:2505.13973 (2025)

